# EQUIP-RD: a benchmark of ancestry disparity across rare-disease variant prioritisation

**DOI:** 10.64898/2026.12.28.26371494

**Authors:** Rafael Peres da Silva, James Breen, Gareth Baynam, Timo Lassmann

## Abstract

**Background:** Variant prioritisation for rare-disease diagnosis relies on reference databases that represent populations unevenly, so variants common in under-represented populations can appear rare. In diagnostics, this effect is difficult to isolate from other factors.

**Results:** We present EQUIP-RD, a benchmark that simulates rare-disease patients by placing pathogenic variants and associated phenotype terms into genomes, and follows each through frequency filtering, variant effect prediction and gene prioritisation, changing one factor at a time. Across 300 variants, one per disease, and 260 genomes from 13 populations, filtering on the global allele frequency left Yoruba genomes with 9.4 times as many candidate variants as European genomes (1.2 times before filtering, reflecting genetic diversity), and Exomiser ranked the causal gene first in 70% of Yoruba against 83% of European patients. Filtering on the group-maximum frequency brought ranking differences within the equivalence margin for represented populations. In populations without reference data, such as the Mbuti and Biaka, an excess of candidates remained, a predictor using allele frequency enlarged it, and the causal gene ranked first in 64% of Mbuti against 84% of control patients; a local panel improved this ranking. We then varied the reference: 100 genomes of matching ancestry approached full-reference performance at a 1% threshold in represented populations, and about 500 approached full-reference candidate counts at 0.1%.

**Conclusions:** EQUIP-RD identifies where ancestry disparity arises, which mitigations reduce it and how performance depends on reference size. Its framework and datasets can guide reference panel design and use, and equip researchers to test methods and assess equity.

## Background

Most rare-disease diagnoses made from an exome or genome follow a similar sequence of steps [1–3]. Because a variant that causes a monogenic disorder is itself rare in the population, the first step removes variants whose frequency in a reference population database exceeds a threshold [1, 4]. The variants that remain, here called candidate variants (every variant that passes the frequency filter, before any scoring or ranking), are then scored by variant effect predictors, and a phenotype-driven prioritisation tool ranks genes or diseases by combining the variant evidence with the patient’s clinical features [3, 5, 6]. A clinical geneticist reviews the top-ranked genes or diseases. Each step therefore has the potential to narrow the search, and the frequency reference sits at the start of it.

Human populations are represented very unevenly in genomic data, and most genomic studies and reference databases are dominated by individuals of European ancestry [7–10]. A variant that is common in an under-represented population can appear rare in such a reference, so a patient from that population retains more candidate variants: the causal variant among more benign variants that the reference does not cover, and therefore more genes to compare with the patient’s phenotype. The clinical consequences are documented. Variant interpretation has been shown to be more effective for people of European ancestry [11], benign variants have been misreported as pathogenic in patients of African or unspecified ancestry [12], and variants of uncertain significance are reported more often in patients outside European populations [13–15]. In a national study of children with rare disease in the United Kingdom and Ireland, children of African ancestry were less likely to receive a genetic diagnosis [16].

Earlier studies have examined ancestry differences at individual steps. Candidate counts after standard filters rise with African ancestry [17], and a population-specific reference reduces them, for example four- to sevenfold with a Middle Eastern variome of 1,111 exomes [18]. New population resources continue to find variation that global references lack [19, 20]. Variant effect predictors can differ across ancestries in the scores they give and in their accuracy [21, 22], although part of this difference reflects allele frequency itself [23]. In real cases from the 100,000 Genomes Project, patients of East African ancestry had about three times more variants prioritised than European patients, although diagnostic yield did not differ after adjustment for other factors [24].

In clinical diagnostic workflows, differences in the completeness of clinical descriptions and in access to testing make it difficult to isolate the contribution of each step to ancestry differences in variant prioritisation. Benchmarks that place known disease variants into genomes hold the causal variant and phenotype profile constant, but those used to evaluate prioritisation tools have not been stratified by ancestry [25, 26]. How much reference data a population needs has also not been measured in this setting.

Here we present EQUIP-RD, a benchmark that places known pathogenic variants and their associated phenotype terms into real genomes and follows each simulated patient through frequency filtering, variant effect prediction and gene prioritisation. The same causal variant and phenotype profile are placed into genomes of every population, so differences between populations are measured with the causal variant and the clinical description held constant. The difference can then be followed from one step to the next and tested against changes to the reference, which studies of single steps do not allow.

The benchmark covers 300 pathogenic variants, one per disease, and genomes from 13 populations, including four groups absent from the Genome Aggregation Database (gnomAD), the reference database used throughout [27]. The reference is varied from no genomes of the matching ancestry group to all of them, and a small local panel is added for the four groups without reference data. The name reflects its purpose: to equip the people who develop and apply rare-disease (RD) genomics, and those working to improve the diversity of reference databases, with a way to measure and improve the equity of diagnosis. The benchmark and its data tables are released as a resource for evaluating new methods on the same simulated patients and for estimating the reference data that under-represented populations need.

## Results

### A benchmark that follows simulated patients through variant prioritisation

To attribute differences between populations to individual steps of variant prioritisation, we built simulated patients from known disease variants and real genomes (Fig. 1a). The benchmark uses 300 pathogenic coding variants, each from a different disease and a different gene, so that variants, genes and diseases correspond one to one (Additional file 2: Table S1). Each variant is placed into a genome at the genotype its inheritance requires, together with a set of phenotype terms of its disease, to form a simulated patient. The diseases cover 18 organ systems from the pool of eligible diseases (Fig. 1b), and the variants are balanced by inheritance and consequence. The genomes come from 13 populations (Table 1): six from the 1000 Genomes Project, whose ancestry groups are represented in the reference database (represented populations); four groups from the Human Genome Diversity Project that are absent from it (groups without reference data); and three control groups sequenced and processed together with them, to reduce differences in sequencing and processing between the groups being compared.

**Fig. 1.**
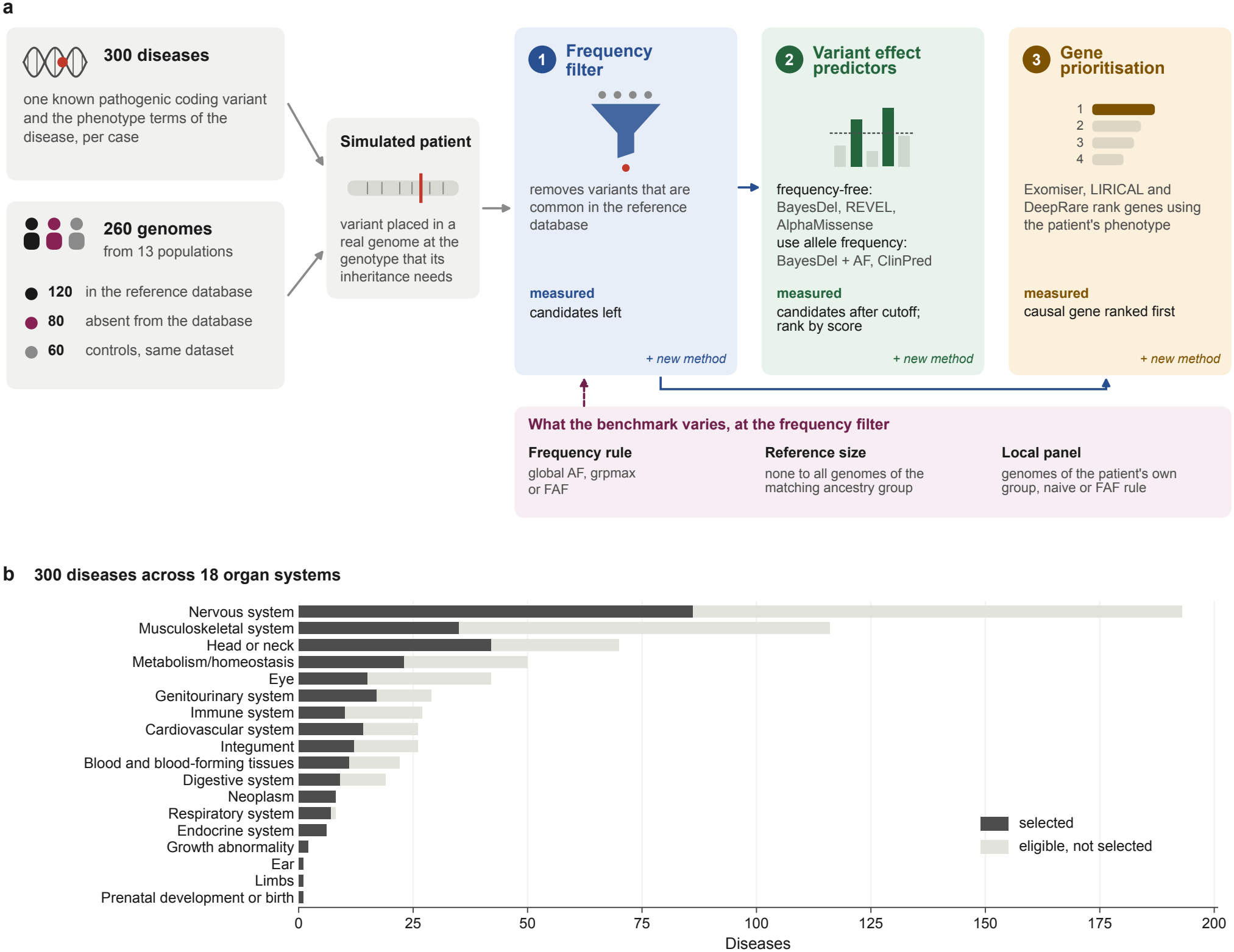
The EQUIP-RD benchmark. **(a)** A known pathogenic variant and the phenotype terms of its disease are placed into a real genome. A frequency filter against the reference database (gnomAD v4.1) defines the candidate variants. Predictors and prioritisation tools separately receive these candidates. The tools also receive phenotype terms and rank genes (DeepRare: diseases). The benchmark varies the frequency filter: the frequency rule, the number of genomes from the population’s matching ancestry group in the reference, and a local panel of the patient’s own group. Any step can be replaced by a new method. **(b)** Diseases by primary organ system: selected (dark) and eligible but not selected (light). FAF, filtering allele frequency; grpmax, group-maximum allele frequency.

**Table 1.** Populations and groups in the benchmark.

| **Group** | **Code** | **Source** | **Genomes** | **Compared with** |
|---|---|---|---|---|
| Yoruba in Ibadan, Nigeria | YRI | 1000 Genomes | 20 | CEU |
| Han Chinese in Beijing | CHB | 1000 Genomes | 20 | CEU |
| Utah residents with Northern and Western European ancestry | CEU | 1000 Genomes | 20 | comparison group |
| Finnish in Finland | FIN | 1000 Genomes | 20 | CEU |
| Punjabi in Lahore, Pakistan | PJL | 1000 Genomes | 20 | CEU |
| Mexican ancestry in Los Angeles | MXL | 1000 Genomes | 20 | CEU |
| Oceanian (Papuan and Bougainville) |  | HGDP, absent from the reference database | 28 | all controls |
| Biaka |  | HGDP, absent from the reference database | 22 | Yoruba controls |
| Mbuti |  | HGDP, absent from the reference database | 13 | Yoruba controls |
| Indigenous Amazonian (Karitiana and Surui) |  | HGDP, absent from the reference database | 17 | all controls |
| Yoruba |  | HGDP, control | 20 |  |
| Han |  | HGDP, control | 20 |  |
| French |  | HGDP, control | 20 |  |

HGDP, Human Genome Diversity Project. Three Amazonian individuals whose genomes are in the gnomAD genome release were excluded (Methods).

Each simulated patient passes through three steps widely used in rare-disease variant prioritisation (Fig. 1a). First, a frequency filter removes variants that are common in the reference database, and the variants that remain are the candidate variants: all variants that pass the filter, before any scoring or ranking. Three frequency rules were compared: the global allele frequency across the whole database; the group-maximum allele frequency (grpmax), the highest allele frequency in any ancestry group of the database; and the filtering allele frequency (FAF), a lower confidence bound of the group frequencies. We refer to the last two, which use the frequencies of the ancestry groups, as population-aware filtering. Unless stated otherwise, results use the grpmax rule. Second, five variant effect predictors were evaluated on the candidates: three frequency-free predictors, which take no allele frequency as input (REVEL, AlphaMissense and BayesDel without allele frequency), and two that use allele frequency (ClinPred and BayesDel with allele frequency) [28–31]. Each was evaluated by the number of candidates that pass its published cutoff and by how often it ranks the causal variant first by score alone. Third, three phenotype-driven prioritisation tools (Exomiser, LIRICAL and DeepRare) [5, 6, 32] received the same frequency-filtered candidates and the phenotype terms and ranked genes or diseases.

Represented populations were compared with European (CEU) genomes and groups without reference data with their controls; we refer to these as the comparison groups. The main outcome is recall at rank 1, the proportion of simulated patients in whom the causal gene (or, for DeepRare, the correct disease) is ranked first; a difference in recall of −0.10 means that the causal gene was ranked first in ten fewer simulated patients out of every hundred. Two groups were considered equivalent when the 95% confidence interval (CI) of their difference in recall lay within ±0.10.

### Filtering on the global allele frequency creates a disparity that population-aware filtering largely removes for represented populations

We first asked at which step a difference arises for represented populations. Genomes of African ancestry carry more genetic variation than genomes of other ancestries [19], and before any filtering a Yoruba (YRI) genome carried 1.24 times as many coding variants as a European (CEU) genome. This difference reflects genetic diversity and does not depend on the reference. Filtering on the global allele frequency enlarged it well beyond this: Yoruba genomes retained 9.4 times as many candidate variants as European genomes (95% CI 9.2 to 9.6; Fig. 2a). The grpmax rule reduced this ratio to 1.70 and brought the other four populations to 0.92 to 1.18 times the European count (range across populations). The FAF gave almost the same ratios (1.78 for Yoruba genomes and 0.94 to 1.19 for the other four populations; Fig. 2a).

**Fig. 2.**
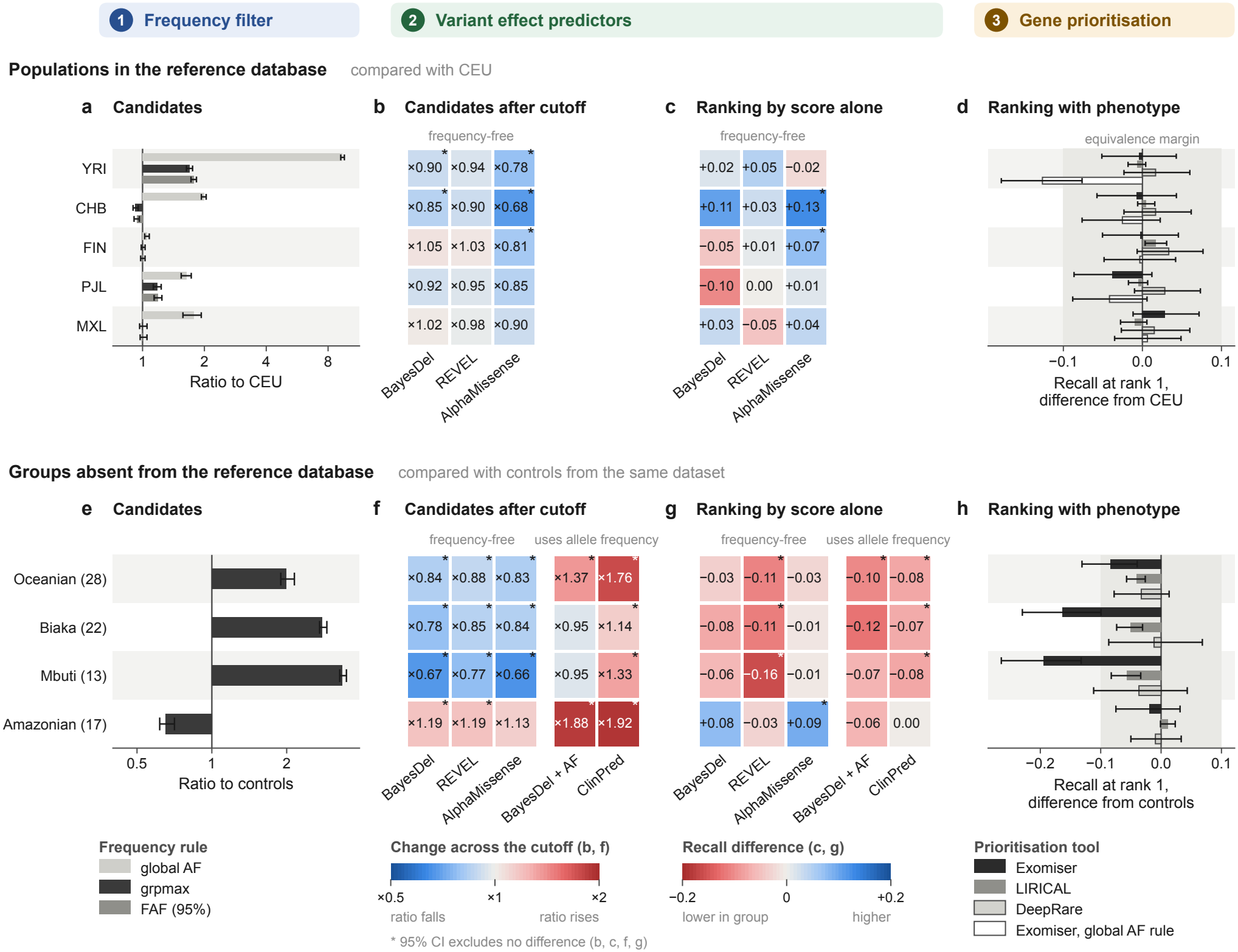
Ancestry disparity at each step of variant prioritisation. Columns follow Fig. 1a: frequency filter; variant effect predictors, as candidates after each cutoff and as ranking by the score alone; and gene prioritisation. Top row: populations represented in the reference database compared with European (CEU) genomes. Bottom row: groups absent from the reference database compared with controls from the same dataset; numbers in brackets are genomes per group. **(a, e)** Candidate variants after the frequency filter, ratio of medians to the comparison group; in **(a)** under three frequency rules. **(b, f)** Change in the candidate ratio across each predictor’s cutoff, on the candidates in the predictor’s annotation set, where a candidate without a score is kept (Methods): ×0.5 means that the ratio to the comparison group halves and ×2 that it doubles. A rise enlarges an excess and reduces a deficit, as in the Amazonian group, which had fewer candidates than its controls. **(c, g)** Recall at rank 1 when the causal variant is ranked by the predictor’s score alone, difference from the comparison group; computed on the diseases whose causal variant the predictor scores (300 for both BayesDel models, 156 for ClinPred, 149 for REVEL and 136 for AlphaMissense). In the top row only the frequency-free predictors are shown, because the frequency inputs of the other two contain these genomes. Asterisks in **(b, c, f, g)**: the 95% CI excludes no difference. **(d, h)** Recall at rank 1 of the causal gene (DeepRare: the correct disease), difference from the comparison group, with 95% CIs; grey band: equivalence margin of ±0.10; open bar: Exomiser under the global rule. FAF, filtering allele frequency; grpmax, group-maximum allele frequency.

The frequency-free predictors did not add to this difference (Fig. 2b). Applying each predictor’s cutoff did not enlarge the excess of candidates in Yoruba genomes. When candidates were ranked by score alone, recall at rank 1 differed from that in European genomes by −0.10 to +0.13 (range across predictors and populations), without a consistent direction (Fig. 2c). The two predictors that use allele frequency were not compared in these populations, because their frequency inputs contain the same 1000 Genomes individuals (Additional file 1: Fig. S1c).

The excess of candidates lowered recall only under the global rule. Under that rule, Exomiser ranked the causal gene first in 70% of Yoruba and 83% of European simulated patients (difference in recall at rank 1 −0.13; 95% CI −0.18 to −0.08; Fig. 2d). Under the grpmax rule, every represented population was equivalent to the European genomes for all three tools (Fig. 2d; Additional file 1: Fig. S2; Additional file 3: Table S2). For represented populations, the disparity therefore depended on the frequency rule.

### Some groups absent from the reference database retain more candidates and show lower recall of the causal gene

The grpmax rule can only use the ancestry groups that the reference database contains. We therefore asked whether the disparity remains for groups absent from it. Under the grpmax rule, the Mbuti, Biaka and Oceanian groups retained between 2.0 (Oceanian) and 3.4 (Mbuti) times as many candidate variants as their controls (Fig. 2e). The Amazonian group was the exception, with fewer candidates than its controls.

At the predictor step, applied to the candidates left by the filter, the two classes of predictor differed (Fig. 2f). The three frequency-free predictors narrowed the excess of candidates in the Mbuti, Biaka and Oceanian groups. ClinPred widened it in every one of these groups. BayesDel with allele frequency widened the excess in Oceanian genomes but not in Mbuti or Biaka genomes, while BayesDel without allele frequency, a separate version of the same method that takes no frequency input, narrowed it in all three. In the Amazonian group, which had fewer candidates than its controls, the ratio to the controls rose across every cutoff: it remained below the controls after the cutoffs of the frequency-free predictors (0.67 to 0.70 times) and reached 1.11 and 1.13 times the controls after those of the two predictors that use allele frequency (Fig. 2f; ratios in Fig. 3f).

**Fig. 3.**
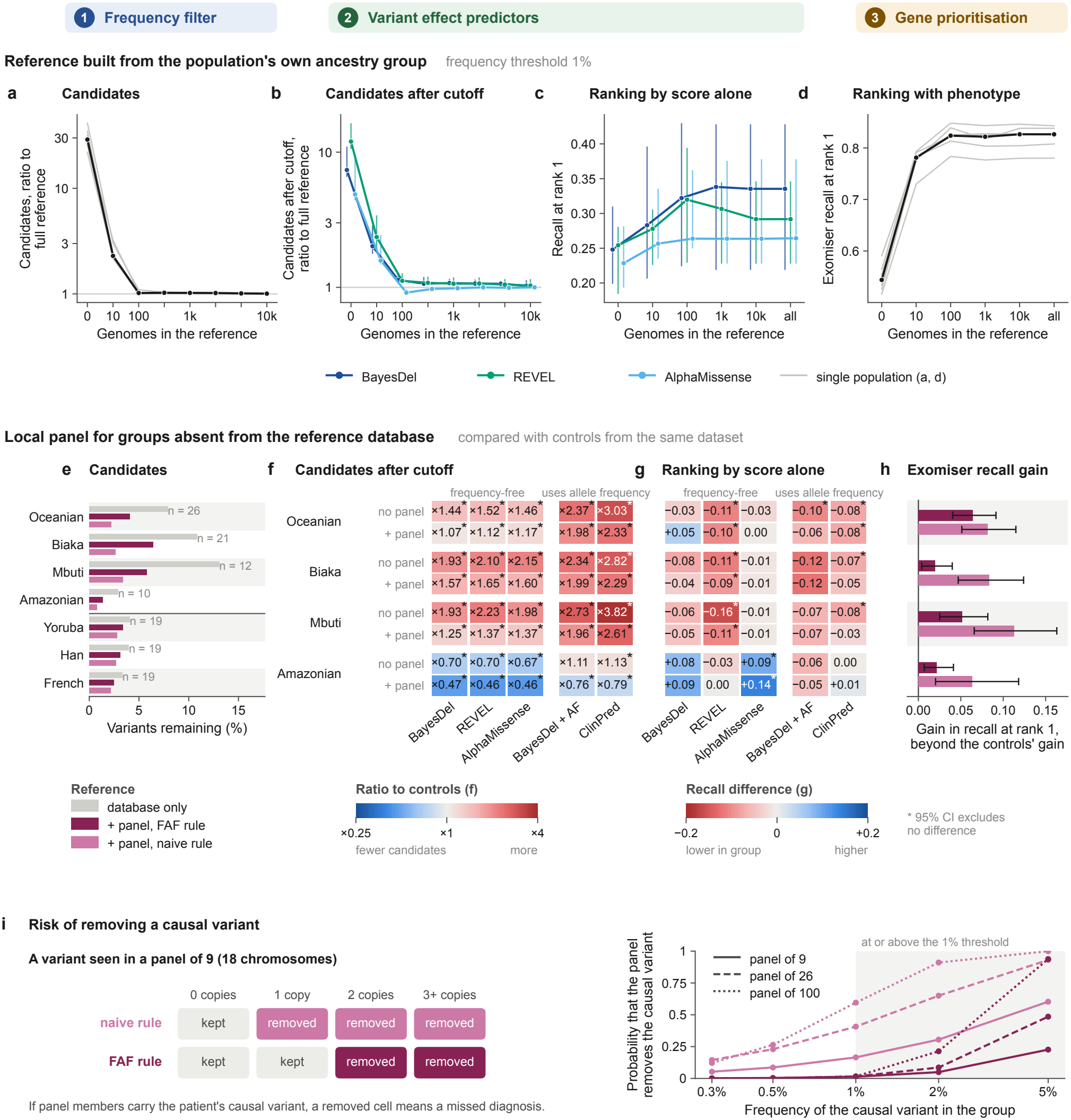
Effect of reference size and local panels on variant prioritisation. Top row: references built from the population’s matching ancestry group of the reference database, from none to all of its genomes, at a 1% threshold. **(a)** Candidate variants relative to the full reference. **(b, c)** Candidates after the cutoff of each frequency-free predictor, relative to the full reference, and recall at rank 1 by the score alone; lines are medians over the six populations and vertical bars their range. The predictors that use allele frequency are shown in Additional file 1: Fig. S1. **(d)** Exomiser recall at rank 1. In **(a, d)**, grey lines are single populations and the black line their median. Bottom rows: groups absent from the reference database, with the reference database alone and with a local panel of unrelated members of their own group. **(e)** Proportion of variants remaining as candidates; n, panel size; the controls below the line received panels in the same way. **(f)** Candidates after each cutoff, ratio to the controls, without and with a panel under the FAF rule. **(g)** Recall at rank 1 by score alone, difference from the controls. Asterisks in **(f, g)**: the 95% CI excludes no difference. **(h**) Gain in Exomiser recall at rank 1 beyond the gain in the controls, under each rule, with 95% CIs. **(i)** Risk of removing a causal variant that is carried in the group. Left: whether each rule keeps or removes a variant observed in zero, one, two, or three or more copies among the 18 chromosomes of a panel of nine individuals. Right: probability that a panel alone removes the causal variant, against the variant’s frequency in the group, for panels of 9, 26 and 100 individuals; colours as in **(e)**. FAF, filtering allele frequency.

In the Mbuti, Biaka and Oceanian groups, REVEL and ClinPred ranked the causal variant first by score alone less often than in the controls, whereas recall with AlphaMissense differed from that in the controls by −0.03 to −0.01, with 95% CIs spanning zero in all three groups (Fig. 2g).

At the prioritisation step, which received the same candidates, Exomiser ranked the causal gene first less often than in the controls in Mbuti, Biaka and Oceanian genomes (Fig. 2h; Additional file 3: Table S2). The largest difference was in Mbuti genomes: the causal gene was ranked first in 64% of Mbuti against 84% of control simulated patients (difference −0.20; 95% CI −0.26 to −0.13). Exomiser recall in the Mbuti and Biaka groups was also lower than in their controls under the global and FAF rules (Additional file 1: Fig. S2). The differences for LIRICAL were smaller and within the equivalence margin in all four groups, and those for DeepRare were smaller still, with 95% CIs spanning zero. The Amazonian group was equivalent to its controls with all three tools. For the Mbuti, Biaka and Oceanian groups, the disparity therefore persisted under population-aware filtering and, with Exomiser, reached the ranking of the causal gene.

### About 100 genomes of matching ancestry approach the full-reference results at a 1% threshold

We next asked how much reference data a population needs for rare-disease variant filtering. For each represented population, we rebuilt the reference from its matching ancestry group alone, using subsets of increasing size, from no genomes to the full group (Fig. 3a–d). With no reference, every variant is a candidate, and genomes retained 22 to 41 times as many candidates as with the full reference at a 1% threshold (range across the six populations; Fig. 3a). A reference of 10 genomes reduced this to 2.2 to 3.2 times, and one of 100 genomes to 1.00 to 1.10 times.

The predictor step and recall showed the same dependence on reference size (Fig. 3b–d). Exomiser ranked the causal gene first in 52% to 59% of simulated patients with no reference, 73% to 79% with 10 genomes and 78% to 85% with 100 genomes, against 78% to 84% with the full reference (Fig. 3d). No causal variant was removed by any of these references.

The number of genomes needed depended on the frequency threshold. At a threshold of 0.1%, 100 genomes left 1.44 to 1.85 times as many candidates as the full reference, and 500 genomes were the smallest reference tested that approached the full-reference candidate count (Additional file 1: Fig. S3). With 100 genomes of matching ancestry, the number of candidates was therefore at most 1.10 times that of the full reference and recall was similar at a 1% threshold (Fig. 3a, d), and more genomes were required as the threshold fell. Genomes from other ancestry groups made up for a small matching group only in part, and least for Yoruba genomes: when the reference comprised all other ancestry groups and only 10 genomes of the matching group, Yoruba genomes still retained 2.57 times as many candidates as with the full reference, against 1.06 to 1.37 times in the other five populations (Additional file 1: Fig. S3).

### A small local panel partly restores recall of the causal gene in groups without reference data when used with the FAF rule

For most groups without reference data, 100 genomes are not yet available, so we tested whether a smaller panel of the patient’s own group could reduce the disparity in the interim. For each of the four groups we added a local panel of unrelated members of the same group, excluding the patient and relatives, to the reference database (panels of about 10 to 26 individuals). A small panel estimates frequencies poorly: in a panel of nine individuals, a variant observed once has an apparent frequency of 1 in 18, far above a 1% threshold. We compared two rules for using the panel. The naive rule uses the allele frequency observed in the panel. The FAF rule uses the FAF computed from the panel [4].

The FAF was developed to decide whether a variant is too common to cause a rare disease given the number of chromosomes in which it was counted, and the reference database reports it for its own ancestry groups. As a lower confidence bound, it removes a variant only when its observed count is unlikely at frequencies below the filtering threshold, and removing a variant in error is the costlier mistake in a filter, because the diagnosis is missed if that variant is the causal one. The FAF calculation also accounts for panel size through the chromosome count: the bound is further below the observed frequency for a small panel and approaches it as the panel grows.

With the FAF rule, the proportion of variants remaining as candidates in Mbuti genomes fell from 13.1% with the reference database alone to 5.8% (Fig. 3e). The panel also reduced the excess of candidates remaining after each predictor’s cutoff (Fig. 3f), but had a smaller effect on ranking by score alone (Fig. 3g). The gain in Exomiser recall at rank 1 exceeded that of the controls, which received panels in the same way, by 0.02 to 0.06 (range across the four groups; Fig. 3h). Recall in the Biaka and Mbuti groups nevertheless remained lower than in their controls.

The naive rule produced a larger gain, of 0.06 to 0.11 (Fig. 3h), because it removes every variant observed in the panel, even once, whereas the FAF rule removes a variant from a panel of nine individuals only when at least two copies are observed (Fig. 3i, left). The same property is a risk for real patients. In the benchmark the causal variant is never present in a panel, so these gains are upper bounds; in real patients a causal variant can be carried by other members of the group, for example a founder variant, and a rule that removes it misses the diagnosis. We estimated this risk analytically (Fig. 3i, right). A panel of nine individuals would remove a causal variant with a frequency of 1% in the group with a probability of 0.17 under the naive rule and 0.014 under the FAF rule. A small local panel therefore reduced the disparity only in part, and the FAF rule reduced the risk of removing a causal variant compared with the naive rule.

## Discussion

By holding causal variants and phenotype profiles constant across populations, EQUIP-RD shows how reference representation affects successive steps of variant prioritisation. Genomes from more genetically diverse populations carry more variants whatever the reference (1.24 times as many coding variants in Yoruba as in European genomes before filtering); the disparity measured here is what an incomplete reference adds to that difference. The grpmax rule brought recall differences within the prespecified equivalence margin for represented populations. In the Mbuti, Biaka and Oceanian groups, more candidate variants remained, which in practice means more variants to review, and Exomiser recall remained lower than in the controls.

Previous studies reported ancestry differences at single steps: more candidate variants in genomes of African ancestry [17], fewer with a population-specific reference [18], and more prioritised variants in patients of East African ancestry without a difference in diagnostic yield after adjustment [24]. With causal variants and phenotypes held constant, the benchmark shows where the excess arises and how much of it reaches the ranking. The three frequency-free predictors reduced the excess in the groups without reference data; the two that use allele frequency did not, and ClinPred enlarged it in all three. This is consistent with a predictor inheriting the gaps of its frequency source, a possible mechanism for the reported ancestry differences in predictor scores and performance [21–23], although the predictors also differ in other respects. The prioritisation tools differed as well: Exomiser lost the most recall in the Mbuti and Biaka groups, whereas LIRICAL stayed within the equivalence margin.

The groups without reference data did not all show an excess. The Amazonian group had fewer candidates than its controls and equivalent recall, possibly because the Admixed American group of the reference database covers much of its common variation, or because of the low genetic diversity reported for the Karitiana and Surui [33].

For represented populations, the disparity depended on the frequency rule, which a laboratory can change. This supports filtering on the grpmax or the FAF over the global frequency, as recommended for clinical variant interpretation [4, 34, 35]. For patients from groups without reference data, a local panel can reduce the number of candidates, but its raw frequencies should not be used for filtering, because in a small panel a variant carried by a single member already exceeds the threshold; the FAF rule avoids most of this risk at the cost of a smaller gain. Predictors and prioritisation tools should be evaluated by ancestry.

EQUIP-RD can also be used to estimate how much reference data a population needs at a chosen frequency threshold. In the six represented populations, about 100 genomes of matching ancestry approached full-reference candidate counts and Exomiser recall at a 1% threshold, and about 500 approached full-reference candidate counts at 0.1%, in line with the frequency resolution of a reference of *N* individuals, 1/(2*N*) (Additional file 1: Fig. S3). Genomes of other ancestries compensated only partly for a small matching group, and least for Yoruba genomes. These sizes indicate an order of magnitude; whether they hold for populations without reference data, particularly small and structured ones, remains to be tested.

The simulated patients that make the comparison controlled also simplify it. Each carries one coding single-nucleotide variant and phenotype terms sampled from disease annotations, and is analysed alone, without parental genomes, which would be expected to reduce the candidates for de novo disorders whatever the reference. The groups without reference data are small (13 to 28 genomes) and come from one dataset. Recall was measured at a 1% threshold. Simulated causal variants are never present in the local panels, so the measured gain from a panel is an upper bound. Real solved cases from under-represented populations would test whether these patterns hold in practice.

## Conclusions

Frequency filtering contributed substantially to ancestry disparity in this benchmark. For represented populations, the grpmax rule brought recall differences within the prespecified equivalence margin, although candidate counts still differed. In the Mbuti, Biaka and Oceanian groups, excess candidates persisted through predictor evaluation and Exomiser ranked the causal gene first less often than in the controls. In the represented populations, about 100 genomes of the matching ancestry group gave Exomiser recall similar to the full reference at a 1% threshold. EQUIP-RD provides a framework to equip researchers to measure these effects on the same simulated patients, test new methods and estimate reference-data needs that can contribute to developing more accurate and equitable diagnosis. Its code and datasets are available for these uses.

## Methods

### Diseases and causal variants

Diseases were selected from ClinVar release 20260728 [36]. Eligible variants were coding single-nucleotide variants classified as pathogenic or likely pathogenic by more than one submitter without conflict, outside the Genome in a Bottle difficult regions [37] and carried by none of the genomes used here. They also had to be absent from ClinVar release 20240730, the release in the Exomiser data bundle, so that the classification was not part of the variant data used by the prioritisation tools; predictors and language models may still have been exposed to some variants through other sources. Selection was stratified by inheritance (autosomal dominant or recessive) and consequence (missense or nonsense), with 75 diseases per stratum (Additional file 1: Table S3) and at least four diseases per primary organ system of the Human Phenotype Ontology (HPO) where the pool allowed [38]. The benchmark comprised 300 diseases, each with one causal gene and one causal variant, so that diseases, genes and variants correspond one to one (Fig. 1b; Additional file 2: Table S1).

### Genomes

The represented populations were six populations of the 1000 Genomes Project, 20 unrelated individuals each, from the high-coverage GRCh38 call set [39, 40]. The groups without reference data (Oceanian, Biaka, Mbuti and Indigenous Amazonian) and the three control groups (Yoruba, Han and French) were whole genomes from the Human Genome Diversity Project [41] (Table 1). These genomes belong to the genome set of gnomAD, not to the exomes used here as the reference. An individual of a group without reference data was excluded when its genome was in the gnomAD v3.1 genome release; this removed three Amazonian individuals and none from the other three groups. The control groups, of 20 individuals each, were not filtered in this way, because the genome set is not part of the reference. All analyses were restricted to the coding sequence of Matched Annotation from NCBI and EMBL-EBI (MANE) v1.5 Select and Plus Clinical transcripts extended by 50 bp, excluding the difficult regions [42].

### Simulated patients

Each causal variant was introduced into every genome at the genotype its inheritance requires: heterozygous for dominant and homozygous for recessive diseases. Each simulated patient was analysed as a single affected individual, without parental genomes or other family members. Each disease received one phenotype profile, used for every genome, sampled to resemble an incomplete clinical description: seven terms from the disease’s annotations, four of them replaced by a more general parent term, plus four unrelated terms, following the randomisation procedure implemented in PhEval [26]. Details are given in Additional file 1.

### Frequency filter

The reference database was gnomAD v4.1 exomes, from which allele frequencies were taken [27]. A variant remained a candidate if its frequency was below 1% or no frequency was available. Thresholds of 1% for recessive and 0.1% for dominant disorders are widely used [2, 4]; we used 1% for every disease so that the same candidate list could be compared across populations and tools, and report candidate counts at 0.1% and 0.5% for the reference-size analysis. Three rules were compared (Fig. 2a, e): the global allele frequency; the group-maximum allele frequency (grpmax, the gnomAD term), the highest frequency among the African/African American, Admixed American, East Asian, Middle Eastern, non-Finnish European and South Asian groups; and the FAF, the lower bound of the 95% confidence interval of the frequency, taken as the maximum over the same groups [4]. Unless stated otherwise, results use the grpmax rule. Most 1000 Genomes individuals are part of the reference database, so a variant seen only in the individual itself would appear in the reference database; for these genomes the individual’s own alleles were removed from its allele counts before filtering, so that each genome was filtered as a new patient’s would be, as in earlier evaluations of frequency filtering and of resources that overlap this database [4, 43, 44].

### Variant effect predictors

Scores for BayesDel with and without allele frequency as input, ClinPred and REVEL were taken from dbNSFP 4.1a, and AlphaMissense scores from its public release [28–31, 45]. The cutoffs were the calibrated thresholds for supporting evidence of pathogenicity for REVEL (0.644) and BayesDel without allele frequency (0.13) [46], and the published cutoffs for ClinPred (0.5), BayesDel with allele frequency (0.0692655) and AlphaMissense (0.564). We call a predictor frequency-free when it takes no allele frequency as an input at the time of scoring; this does not exclude population data in its training. AlphaMissense, for example, was trained on variant frequencies in human and primate populations [29].

Each predictor was evaluated on the candidates of each genome in two ways. First, we took the candidates in the predictor’s annotation set: the candidates listed in dbNSFP for the four predictors taken from it, and the candidates with a score for AlphaMissense. Among them we counted those that passed the cutoff or had no score from that predictor, and expressed the count as a ratio to the comparison group; the change across the cutoff is this ratio divided by the same ratio before the cutoff, on the same annotation set (Fig. 2b, f). Second, we ranked the candidates by the predictor’s score alone and recorded the rank of the causal variant, counting ties against it; recall at rank 1 was computed over the diseases whose causal variant the predictor scores (Fig. 2c, g). The predictors that use allele frequency take it partly from data that include the 1000 Genomes individuals, and their scores cannot be recomputed without them; they were therefore not compared in these populations (Additional file 1: Supplementary Methods and Fig. S1c).

### Gene prioritisation

Exomiser 15.1.0 with data release 2406 was run with its own frequency sources and ClinVar whitelist disabled, so that allele frequency entered only through the filter above; it scored variant pathogenicity with REVEL and MVP [5, 28, 47]. Each simulated patient was run as a single sample under the inheritance model of its disease, autosomal dominant or autosomal recessive (homozygous and compound heterozygous), with Exomiser’s frequency limits for these models disabled. LIRICAL 2.4.1 received the same candidates and phenotype terms; it applies an internal frequency factor from the Exomiser data that cannot be disabled [6]. Both tools were run on every genome.

DeepRare is an agentic diagnosis system that uses a language model and its own Exomiser installation (version 14.1.0, data release 2402, with its own frequency sources) and requires GRCh37 input [32]. It was run with Claude Haiku 5.5 as its language model and web search disabled, on the same candidates converted to GRCh37 (the causal variant converted in every case), for two genomes per population, because each simulated patient requires many language-model calls. DeepRare returns ranked diseases; a second language model (Claude Sonnet 5.5) compared each proposed disease with the true disease, given the true disease’s name and identifier and the causal gene, and the rank of the first proposal judged to be the same disease entry was recorded. For Exomiser and LIRICAL the outcome was the rank of the causal gene (Fig. 2d, h). In all cases, a causal variant removed by the filter counted as a miss. The instruction given to the judging model and the software versions are listed in Additional file 1.

### Reference size

For each 1000 Genomes population, the reference was replaced by the matching ancestry group of the reference database (Fig. 3a–d; African/African American for YRI, East Asian for CHB, non-Finnish European for CEU, Finnish for FIN, South Asian for PJL and Admixed American for MXL). We used the database’s down-sampled subsets of 10, 100, 500, 1,000, 2,000, 5,000 and 10,000 individuals and the full group, and no reference as the lower end, and filtered on the frequency in that group alone. The down-sampled counts were also used for the causal variants, so that a causal variant seen in a small reference would be removed as it would be for a real patient. Individuals’ own alleles could not be removed from the down-sampled subsets. Candidate counts were obtained at thresholds of 0.1%, 0.5% and 1%. Exomiser was run at 1% for references of 10, 100, 1,000 and 10,000 individuals and the full group on all 20 genomes of each population, and with no reference on five genomes of each population. In a second design, the group’s down-sampled genomes were added to the other ancestry groups and filtered with the grpmax rule (Additional file 1: Fig. S3).

### Local reference panel

For each genome of a group without reference data or of a control group, the panel consisted of the other members of its group (Fig. 3e–i), excluding relatives to the second degree (KING kinship above 0.0884) [48]. Related individuals were removed one at a time, starting with the individual with the most relatives, until no related pair remained.

Two rules for the panel frequency were compared. The naive rule used the allele frequency observed in the panel, the allele count divided by the number of chromosomes. The FAF rule used the FAF [4] computed from the same counts: the highest population frequency at which a count as high as the one observed would occur with a probability of at most 5% under a Poisson distribution. It is a lower confidence bound of the frequency and so allows for the sampling error of a small panel; a variant observed once is assigned an FAF of zero. In a panel of nine individuals (18 chromosomes) and at a 1% threshold, the naive rule therefore removed a variant observed once (1 in 18, 5.6%) and the FAF rule a variant observed at least twice (Fig. 3i).

Under either rule, the panel frequency was combined with the reference database by taking the higher of the two frequencies. Controls received panels in the same way, and the gain of each group without reference data was expressed beyond the gain of its controls. For a comparison at equal size, all panels were also down-sampled to nine individuals by repeated random draws (Additional file 1: Fig. S4a). To estimate the risk that a panel removes a real causal variant, we computed the probability that a panel alone removes a variant carried in the group, from the binomial distribution of the variant’s copies among the panel’s chromosomes, for each rule, panel size and frequency in the group (Fig. 3i).

### Statistical analysis

The unit of analysis was the genome. Candidate counts were summarised by the median over genomes and compared as a ratio of medians. Recall was compared as a difference between a group and its comparison group over the same diseases. CIs were 95% percentile intervals from 10,000 bootstrap replicates; each replicate drew one sample of diseases, shared by both groups, and resampled genomes within each group. The local panels were held fixed across replicates. A group was called equivalent to its comparison group when the whole CI of the recall difference lay within ±0.10. This classification took precedence over a directional difference: an interval could exclude zero and still meet the equivalence criterion. Otherwise, a group was called lower when the whole CI lay below zero, higher when it lay above zero, and not resolved when it included zero. The recall comparisons of the groups without reference data with their controls for Exomiser and LIRICAL at rank 1 formed one family, adjusted for multiple testing by the Holm method. The equivalence margin, the frequency thresholds, the predictor cutoffs and the comparisons were specified before the corresponding analyses.

## Supporting information

table1_pathogenic_variants

table2_comparisons

## Data Availability

All data used are openly available. The genomes are from the 1000 Genomes Project high-coverage call set and the Human Genome Diversity Project. The reference database (gnomAD v4.1), ClinVar, the Human Phenotype Ontology, dbNSFP 4.1a and AlphaMissense are public resources. The benchmark, including the 300 diseases with their causal variants and phenotype profiles, the genome manifest, per-case ranks, code and all source-data tables, is available at https://github.com/tkria/equip-rd-benchmark and archived at Zenodo (https://doi.org/10.5281/zenodo.25533817). Predictor scores from dbNSFP are not redistributed, under its licence; the scripts that extracted them are included.

## Abbreviations

CEU: Utah residents with Northern and Western European ancestry
CHB: Han Chinese in Beijing
CI: confidence interval
FAF: filtering allele frequency
FIN: Finnish in Finland
gnomAD: Genome Aggregation Database
grpmax: group-maximum allele frequency
HGDP: Human Genome Diversity Project
HPO: Human Phenotype Ontology
MANE: Matched Annotation from NCBI and EMBL-EBI
MXL: Mexican ancestry in Los Angeles
PJL: Punjabi in Lahore
RD: rare disease
YRI: Yoruba in Ibadan

## Supplementary information

**Additional file 1** (PDF). Supplementary methods, supplementary results, Figures S1–S4 and Table S3 (diseases by inheritance and consequence).

**Additional file 2** (TSV). Table S1: the 300 diseases with their causal variants, inheritance, consequence and organ system.

**Additional file 3** (TSV). Table S2: every recall comparison with its 95% CI, minimum detectable difference, adjusted *p*-value and verdict, and the gains in recall from the local panel.

## Declarations

### Availability of data and materials

The genomes are public: the 1000 Genomes Project high-coverage call set and the Human Genome Diversity Project whole genomes. The reference database (gnomAD v4.1), ClinVar, the Human Phenotype Ontology, dbNSFP 4.1a and AlphaMissense are public resources. The benchmark is available at https://github.com/tkria/equip-rd-benchmark and archived at Zenodo (https://doi.org/10.5281/zenodo.25533817). It contains the 300 diseases with their causal variants and phenotype profiles, the manifest of the 260 genomes, the coding variants and frequency decisions of the 1000 Genomes genomes, a script that rebuilds the Human Genome Diversity Project genomes from their public release, the per-case ranks of Exomiser, LIRICAL and DeepRare, code to build the cases and score a new method, and all source-data tables behind the figures and the numbers in the text. Code is under the Apache-2.0 licence and data under CC BY 4.0. Predictor scores from dbNSFP are not redistributed, under its licence; the scripts that extracted them are included.

### AI disclosure statement

Large language models were used throughout the preparation of this work. Claude Opus 5.5 (Anthropic), used through Claude Code, and GPT-Sol 5.6 (OpenAI), used through Codex, assisted in writing and testing the analysis and pipeline code and the code that draws the figures. The text of the manuscript was written over many rounds of exchange with these models: the authors decided the content, proofread each version and returned their corrections and changes to the models for the next round. The authors verified all code, results and text and take full responsibility for the content of this publication.

