## Supplementary material for "EQUIP-RD: a benchmark of ancestry disparity across rare-disease variant prioritisation": supp_text

### Additional file 1: Supplementary methods, results and figures

#### Supplementary Methods

##### Phenotype profiles

Each disease received one phenotype profile, used for every genome into which its causal variant was placed. Seven terms were drawn from the disease's HPO annotations, matching the median number of observed terms per case in Phenopacket Store. Four of the seven were replaced by their direct parent term, to represent a less specific clinical description, and four terms unrelated to the disease were added, using the PhEval randomisation procedure with a scramble factor of 0.5 [1]. A profile therefore holds up to eleven terms.

##### BayesDel with allele frequency in the 1000 Genomes populations

BayesDel with allele frequency takes its frequency input from 1000 Genomes phase 3 and ExAC, which include the 1000 Genomes individuals analysed here. A variant carried only by the individual itself therefore appears more common to this predictor, and so less likely to be pathogenic, than it would for a new patient. To estimate the size of this effect, we modelled the score with allele frequency as a function of the score without allele frequency and the frequency input, fitted on dbNSFP variants outside the benchmark (held-out $R^2$ of 0.994), and re-estimated each candidate's score after removing the individual's own alleles from the 1000 Genomes phase 3 counts. The ExAC counts could not be corrected, and ClinPred, which also uses allele-frequency features, could not be re-estimated. The re-estimated scores are used only in Fig. S1c; because neither predictor that uses allele frequency can be fully corrected, these two predictors are not compared across the 1000 Genomes populations in the main text.

##### DeepRare

DeepRare [2] was run in its genotype-aware mode, with phenotype terms and a variant file as input, Claude Haiku 5.5 as its language model, live web search disabled and BioLORD-2023-C embeddings for retrieval of similar cases. Its internal Exomiser (version 14.1.0, data release 2402) uses its own frequency sources. DeepRare requires GRCh37 coordinates, so each candidate file was converted from GRCh38 with CrossMap; records that could not be converted were dropped, and the causal variant converted in every case. The analysis used two genomes per population, the same for every disease.

DeepRare returns a ranked list of diseases. Each proposal was compared with the true diagnosis by a second language model (Claude Sonnet 5.5) with the following instruction, given the true disease name and identifier, the causal gene and the numbered proposals:

> For each proposal give two booleans. strict: it is the SAME disease entry as the true diagnosis (a synonym or the same OMIM/Orphanet entry; a different subtype, a broader category, a related or different disease is false). lenient: strict, OR the proposal names the same disease/syndrome without specifying the subtype or locus (e.g. 'Coffin-Siris syndrome' for 'Coffin-Siris syndrome 2'), provided it is not a different disease and the causal gene is not contradicted.

The main outcome is the rank of the first proposal judged strict. These judgements were not manually validated.

##### Relatedness and local panels

Kinship among the HGDP genomes was estimated with the KING-robust estimator [3], as implemented in Hail, on 200,053 common variants pruned for linkage disequilibrium. Pairs with a kinship coefficient above 0.0884, the lower bound for second-degree relatives, were treated as related. For each genome, the panel consisted of the other members of its group without the genome itself and its relatives; related individuals were removed one at a time, starting with the individual with the most relatives, until no related pair remained. The resulting subsets are unrelated but not necessarily the largest possible. Related individuals were not removed from the genomes analysed as simulated patients.

##### Statistical analysis

For each comparison, each of 10,000 bootstrap replicates drew one sample of diseases with replacement, used by both groups, and resampled the genomes of each group with replacement; the 95% CI is the percentile interval of the replicate estimates. Candidate ratios are ratios of medians over genomes. The minimum detectable difference reported in Table S2 is the difference that would be detected with 80% power at the 5% level, computed as $(1.96 + 0.84)$ times the bootstrap standard error. The bootstrap $p$-values of the primary family (Exomiser and LIRICAL, groups without reference data against their controls, rank 1) were adjusted by the Holm method.

##### Software and data versions

| Resource | Version |
| --- | --- |
| gnomAD exomes | v4.1 |
| ClinVar | releases 20240730 (exclusion) and 20260728 (selection) |
| Human Phenotype Ontology and annotations | v2026-06-23 |
| Analysis region | MANE v1.5 Select and Plus Clinical coding sequence ± 50 bp, minus Genome in a Bottle v3.6 difficult regions |
| 1000 Genomes | high-coverage GRCh38 call set |
| Human Genome Diversity Project | whole-genome call set [4] |
| dbNSFP | 4.1a (BayesDel with and without allele frequency, ClinPred, REVEL) |
| AlphaMissense | public release [5] |
| Exomiser | 15.1.0, data release 2406 |
| LIRICAL | 2.4.1 |
| DeepRare | genotype-aware mode with Exomiser 14.1.0, data release 2402 |
| Language models | Claude Haiku 5.5 (DeepRare), Claude Sonnet 5.5 (comparison of proposed and true diseases) |

#### Supplementary Results

**Benchmark design (Table S3).** The 300 diseases are split equally across the four combinations of inheritance and consequence, so that no single class of variant dominates the results. The 1000 Genomes populations contribute 20 genomes each; the groups absent from the reference database contribute between 13 and 28, which widens their CIs.

**Variant effect predictors and reference size (Fig. S1).** All five predictors follow the same reference-size curve for candidate counts (Fig. S1a). Ranking by score alone differs between them (Fig. S1b): ClinPred depends strongly on the reference, whereas BayesDel with allele frequency, which carries its own frequency information, changes little. The model-based re-estimation after removing each genome's own alleles from BayesDel's frequency input lowered recall in every 1000 Genomes population (Fig. S1c), consistent with the published scores of these genomes benefiting from their inclusion in the predictor's frequency data. Keeping the candidates outside a predictor's annotation set brings each ratio back close to the ratio after the frequency filter alone (Fig. S1d), and recall at rank 5 shows the same pattern as at rank 1 (Fig. S1e, f).

**Prioritisation tools under each frequency rule (Fig. S2).** Recall at ranks 1 and 5 is shown for each tool and population. The global rule lowers Exomiser's recall most in the African populations; the group-maximum allele frequency (grpmax) and filtering allele frequency (FAF) rules give almost identical results. At rank 5 the differences between groups are smaller.

**Reference size at three thresholds (Fig. S3).** Candidate counts approached the full-reference values at about 100 genomes for a 1% threshold and about 500 for 0.1%. When 10 genomes of a population's own group were added to the other ancestry groups, most populations came close to the full-reference result, whereas Yoruba genomes still retained 2.57 times as many candidates, which indicates that the other groups cover African variation poorly.

**Sensitivity analyses of the local panel (Fig. S4).** At an equal panel size of nine, every group without reference data lost more candidates than its controls under both rules (Fig. S4a). Using all members instead of unrelated members changed the results little (Fig. S4b). For the controls, a panel of nine from another dataset gave results close to a panel of nine from their own dataset (Fig. S4c). Of the known pathogenic variants carried by the genomes, the naive rule removed a substantial proportion in several groups, whereas the FAF rule removed them in Biaka genomes only (Fig. S4d). At the predictor step, the naive rule reduced candidate ratios further than the FAF rule (Fig. S4e, f), consistent with its larger effect at the filter.

### Supplementary Figures

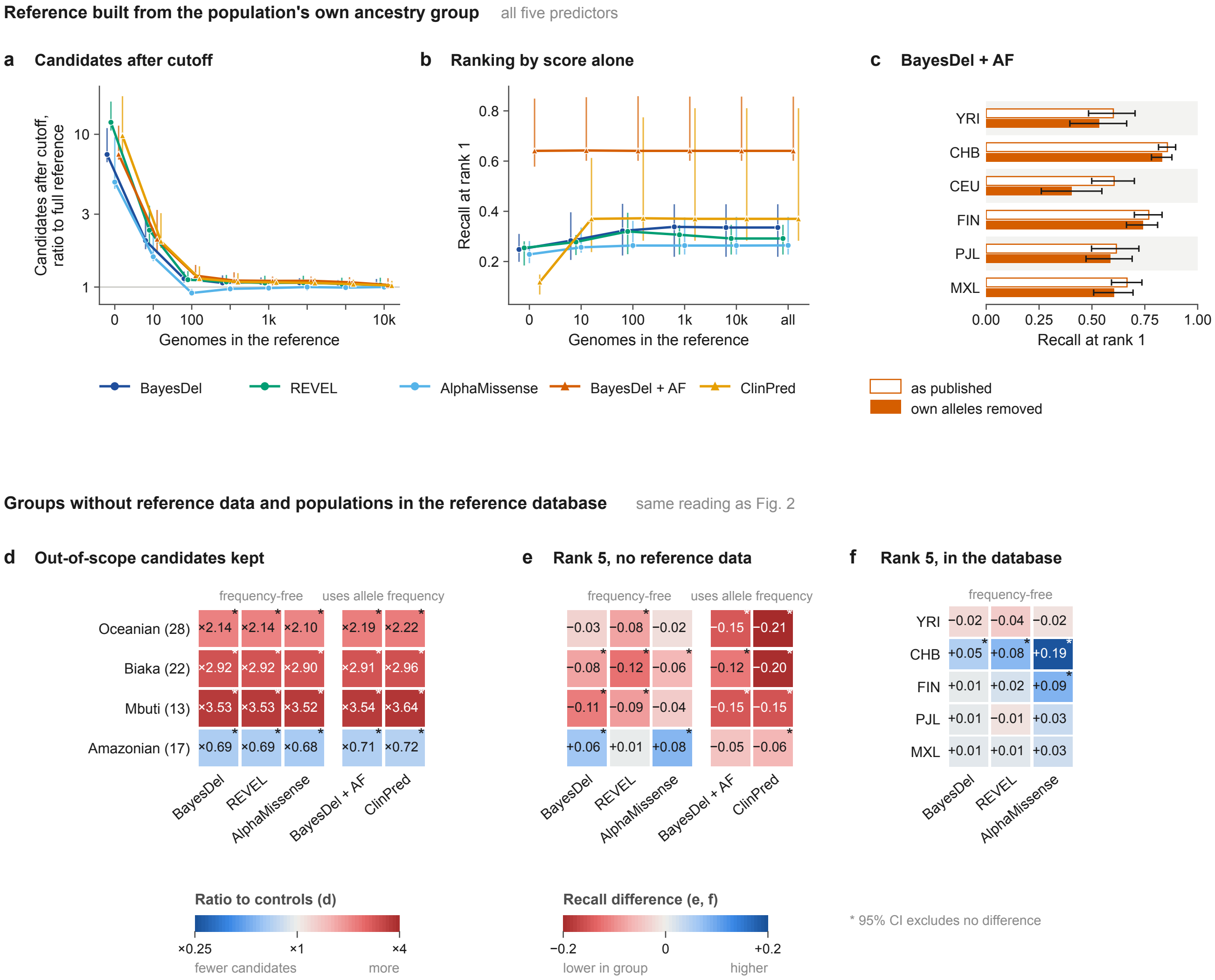



**Fig. S1.** Variant effect predictors: all five predictors and additional outcomes. (**a**, **b**) All five predictors against the number of genomes in the reference: candidates after each cutoff relative to the full reference, and recall at rank 1 by score alone; lines are medians over the six populations and vertical bars their range. (**c**) BayesDel with allele frequency in the 1000 Genomes populations: published scores (open) and model-based re-estimates after removing each genome's own alleles from the 1000 Genomes frequency input (filled); ExAC counts remain uncorrected; 95% CIs. (**d**) Groups absent from the reference database: candidates after each cutoff, ratio to controls, keeping the candidates outside the predictor's annotation set. (**e**, **f**) Recall at rank 5 by score alone, difference from the comparison group, for groups absent from the reference database and for populations represented in it (frequency-free predictors only). Asterisks: the 95% CI excludes no difference.

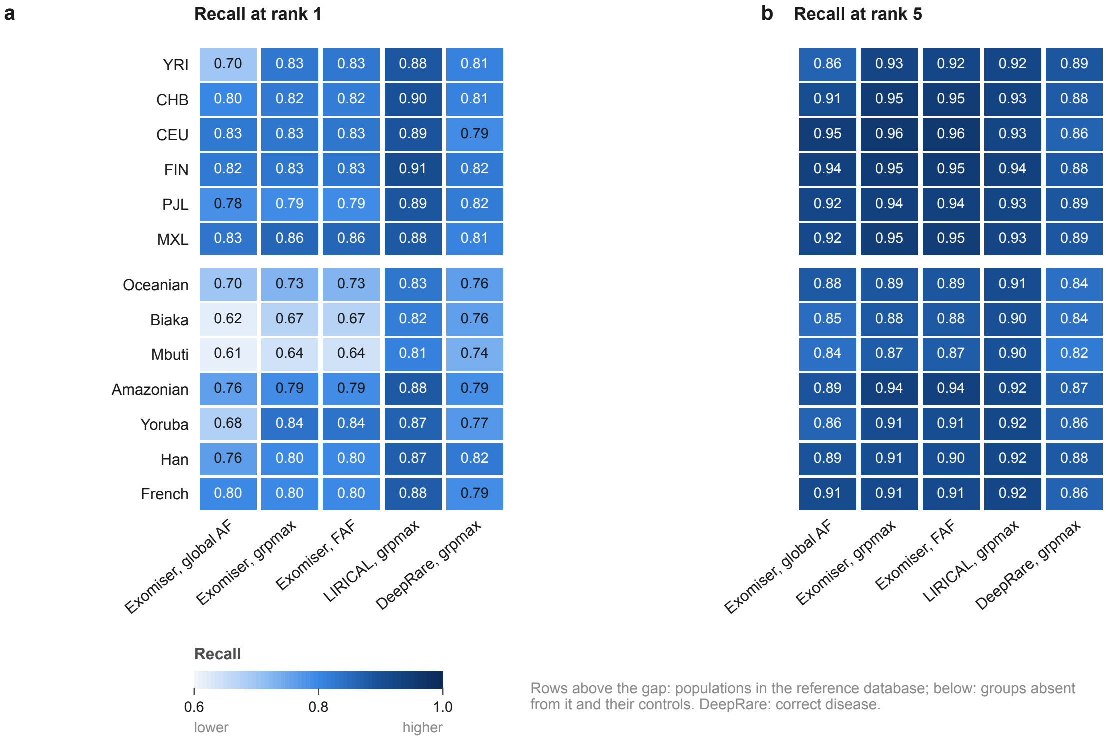



**Fig. S2.** Recall of each prioritisation tool at rank 1 (**a**) and rank 5 (**b**) in every population, under the global, grpmax and FAF rules. LIRICAL and DeepRare were run under the grpmax rule; DeepRare is scored on the correct disease. Rows above the gap: populations represented in the reference database; below: groups absent from it and their controls. FAF, filtering allele frequency; grpmax, group-maximum allele frequency.

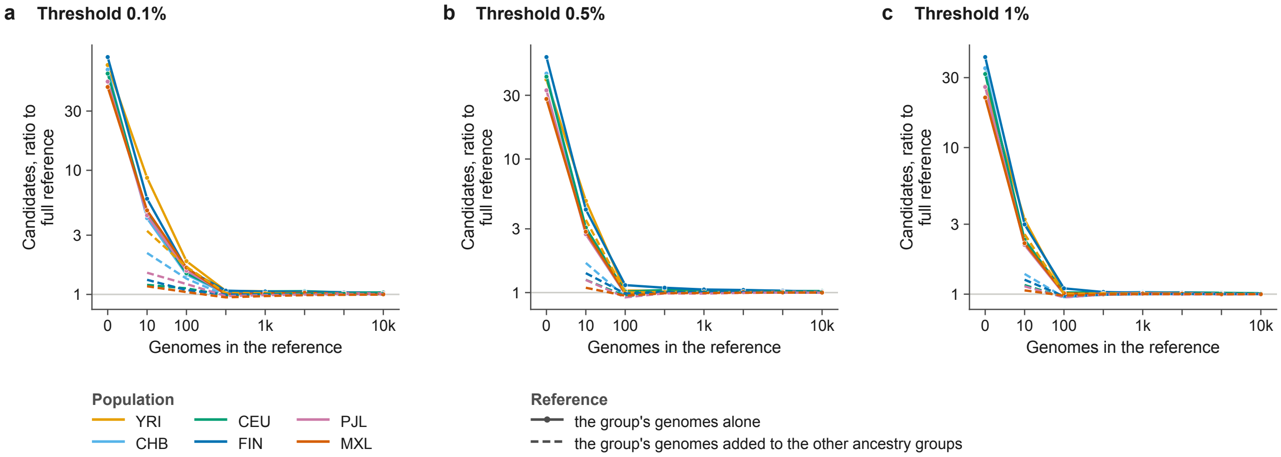



**Fig. S3.** Candidate variants against the number of genomes in the reference, relative to the full ancestry group of the reference database, at frequency thresholds of 0.1% (**a**), 0.5% (**b**) and 1% (**c**). Solid lines: a reference made of the matching ancestry group alone; dashed lines: the group's genomes added to the other ancestry groups.

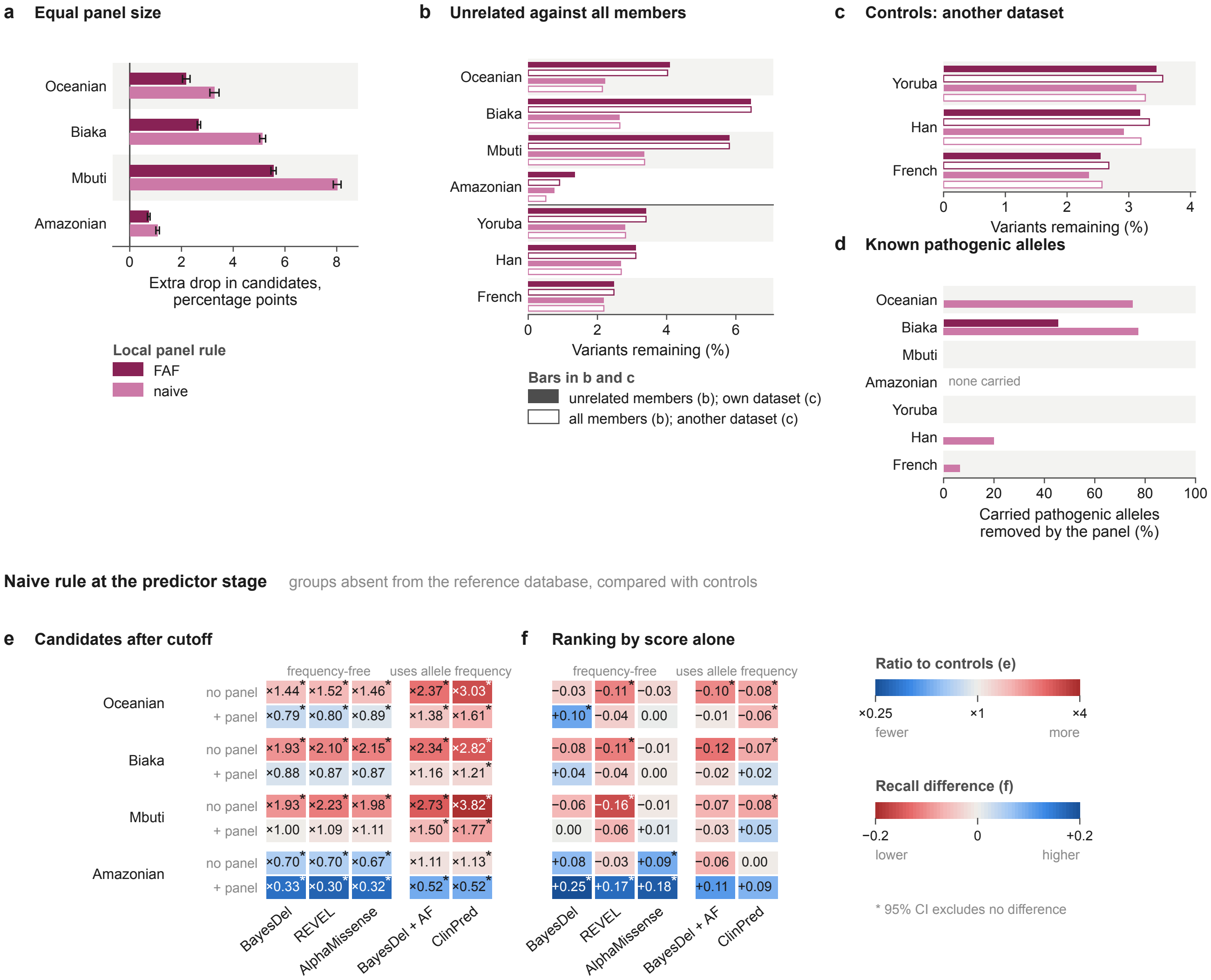


**Fig. S4.** Sensitivity analyses of the local panel. (**a**) Extra drop in candidates beyond the controls' drop when every group and its controls receive a panel of nine individuals (repeated random draws); 95% CIs. (**b**) Proportion of variants remaining as candidates with a panel of unrelated members (filled) and of all members (outlined). (**c**) Controls with a panel of nine from their own dataset (filled) and from another dataset (outlined). (**d**) Proportion of the known pathogenic variants carried by each group's genomes that the panel alone removes; groups with no bar carried no such variant or had none removed. (**e**, **f**) The naive rule at the predictor step, as in Fig. 3f, g. Wine: FAF rule; pink: naive rule. FAF, filtering allele frequency.

#### Supplementary Tables

**Table S3.** Diseases in the benchmark by inheritance and consequence of the causal variant.

| Inheritance | Consequence | Diseases |
| --- | --- | --- |
| Autosomal dominant | Missense | 75 |
| Autosomal dominant | Nonsense | 75 |
| Autosomal recessive | Missense | 75 |
| Autosomal recessive | Nonsense | 75 |

**Additional file 2: Table S1** (`Supplementary_Table_1_diseases.tsv`). The 300 diseases: gene, disease name and identifiers, causal variant (GRCh38), ClinVar record and significance, inheritance, genotype placed into the genomes, consequence, primary organ system and number of phenotype terms.

**Additional file 3: Table S2** (`Supplementary_Table_2_comparisons.tsv`). Every recall comparison: population or group against its comparison group, by prioritisation tool, frequency rule and rank, with the difference, its 95% bootstrap CI, the minimum detectable difference, the Holm-adjusted $p$-value for the primary comparisons and the verdict (equivalent within ±0.10, lower, higher or not resolved), and the gains in recall from the local panel beyond the controls' gain. Equivalence takes precedence over a directional verdict, so an interval can exclude zero and still be classified as equivalent. The table's label "calibrated rule" refers to the FAF rule.
